# Impact of Botswana’s 2-dose HPV vaccination program on HPV prevalence among women with HIV, 2023–2024

**DOI:** 10.64898/2026.12.16.26370145

**Authors:** Anikie Mathoma, Nhlanhla Nthoiwa, Rayleen M. Lewis, Naledi Nyepetsi, Troy D. Querec, Juanita Onyekwuluje, Jared Omolo, Chelsea Morroni, Rebecca Luckett, Lauri E. Markowitz, Julia W. Gargano, Doreen Ramogola-Masire

## Abstract

In 2015, Botswana introduced 2-dose quadrivalent (4vHPV) human papillomavirus (HPV) vaccination for girls aged 9–13 years. We assessed HPV vaccine impact among sexually experienced women living with HIV (WLHIV) aged 18–22 years using repeat cross-sectional studies conducted in 2019–2020 and 2023–2024 (first vaccinated cohort). Participants self-reported demographic, vaccination, and behavioral characteristics. Vaccination was verified using school and health facility records for 2023–2024 participants. Self-collected vaginal swabs were tested for 28 HPV types. Prevalences of 4vHPV types (HPV6/11/16/18) and 24 non-4vHPV types in 2023–2024 (N=175) were compared to prevalences in 2019–2020 (N=265) using prevalence ratios adjusted for demographic and sexual behavior characteristics (aPR) among sexually experienced WLHIV with valid HPV typing results. In 2023–2024, 122 WLHIV had non-perinatally acquired HIV (WLHIV-nPA) and 53 had perinatally-acquired HIV (WLHIV-PA). The 2019–2020 study included 200 WLHIV-nPA and 65 WLHIV-PA. Most WLHIV (89.1%) in 2023–2024 had received ≥1 HPV vaccine dose. 4vHPV-type prevalence was 80% lower in 2023– 2024 than 2019–2020 (7.4% vs 37.4%; aPR [95% CI]: 0.20 [0.12, 0.36]) among WLHIV overall, 70% lower among WLHIV-nPA (9.8% vs 36.0%; aPR: 0.30 [0.16, 0.53]), and 96% lower among WLHIV-PA (1.9% vs. 41.5%; aPR: 0.04 [0.01, 0.32]). Non-4vHPV-type prevalence (range: 81.1%–86.9%) was comparable between 2023–2024 and 2019–2020 in each group (aPR range: 1.00–1.02). Our study demonstrates impact of Botswana’s high-coverage, school-based 2-dose 4vHPV vaccination program on vaccine-type prevalence among young WLHIV, which could lead to reductions in cervical cancer in Botswana.

## Background

Cervical cancer, primarily caused by human papillomavirus (HPV) infection, is the second most prevalent cancer among women in sub-Saharan Africa [1]. In 2024, cervical cancer was the leading cause of cancer mortality among women in Botswana and the second leading cause of cancer mortality in Africa [2]. Compared with women without HIV, women living with HIV (WLHIV) have an increased risk of cervical cancer because of an impaired immune response to HPV; approximately 1 in 5 cervical cancers in sub-Saharan Africa are among WLHIV [3, 4].

Additionally, WLHIV are disproportionately affected by HPV infection [5–7]. In Botswana, higher prevalence of high-risk (HR), or oncogenic, HPV has been observed among WLHIV than among women without HIV (HR-HPV: 72.9% vs 53.8%) [7]. The burden of HPV infection is further compounded by the country’s adult HIV prevalence which remains high (20.8%), with females aged 15–64 years bearing the highest prevalence (26.2%) [8].

HPV vaccines, including bivalent, quadrivalent, and nonavalent vaccines, have an excellent safety profile, high immunogenicity, and high efficacy among the HIV-negative populations [9–16]. However, while ample evidence exists on the immunogenicity and safety of HPV vaccines among women with HIV [17], there are limited data on vaccine efficacy and effectiveness among WLHIV, especially in low and middle income countries (LMICs) [18–20]. In 2014, the World Health Organization (WHO) recommended a 2-dose schedule of HPV vaccination for persons starting the vaccine series before age 15 years and a 3-dose schedule for persons living with HIV starting the series at any age [21]. In 2015, Botswana became one of the first countries in Africa to introduce HPV vaccine into the national immunization program and deliver a 2-dose schedule of quadrivalent HPV (4vHPV) vaccine targeting HPV types 6, 11, 16, and 18 for the prevention of cervical and other HPV-associated cancers in girls [22, 23]. Impact of HPV vaccination programs has been demonstrated in many high-income countries through the reduction in prevalence of HPV vaccine-targeted types and other HPV-attributable outcomes [24]. However, there is a paucity of data on the impact of HPV vaccination programs in LMICS and, especially, among persons living with HIV. Impact studies in LMICs are limited to efforts conducted in Rwanda, Bhutan, and South Africa, with the South African study focusing on impact of its bivalent vaccination program among women with and without HIV [25–27].

In 2019–2020, a collaboration between the University of Botswana (UB), Botswana Ministry of Health (MoH), and United States Centers for Disease Control and Prevention (CDC) established a baseline prevalence among primarily unvaccinated cohorts of 18–22-year-old male and female university students and 18–22-year-old WLHIV in Botswana [7, 28]. The findings from the study indicated that among WLHIV, over one-third had vaccine-type HPV detected [7]. Building on these 2019–2020 HPV prevalence data, we conducted a repeat cross-sectional study to evaluate the impact of Botswana’s 2-dose HPV vaccination program on HPV prevalence among WLHIV in the first cohort age-eligible for vaccination through the national vaccination program.

## Methods

### Study Design, Setting and Population

A repeat cross-sectional study was conducted in 2023–2024 among persons aged 18–22 years similar to the 2019–2020 study to enable comparison of HPV prevalence between the two study periods [7, 28]. This study included men and women, mostly without HIV, recruited from the University of Botswana, and WLHIV, recruited from HIV clinics in and around Gaborone; the present report focuses on WLHIV. The 2019–2020 study enrolled predominantly unvaccinated young WLHIV because that cohort had not been eligible for the national HPV vaccination program (a small number had been eligible for a demonstration project), [7] while the 2023– 2024 study included WLHIV who had been age-eligible for the initial multi-age cohort of the national HPV vaccination program. For the 2023–2024 study, two hundred women were recruited from the HIV clinics in and around Gaborone using the same procedures and methods as those described for the 2019–2020 study [7, 28]. The sample size was determined based on a companion study to assess HPV antibody levels. Women who self-reported being currently pregnant were excluded. As designed, the repeat cross-sectional study was planned to start five years after the 2019–2020 study began (1 participant was recruited in January 2021) to enroll a full 5-year vaccinated cohort. Because the repeat cross-sectional study began four, rather than five, years after the 2019–2020 study, 22-year-olds were excluded until 2024 since they were not likely to have been age-eligible for vaccination. Of note, seven women participated in both the 2019–2020 and 2023–2024 studies. Excluding these women did not result in meaningful changes to study findings, so they were included in all analyses described below.

### Sources of data collection

Similar to the 2019–2020 study, all eligible, consenting women with HIV completed a short interview including questions about sexual behavior, pregnancy history, smoking status, age at antiretroviral therapy (ART) initiation, and whether HIV was acquired perinatally. Furthermore, the women were asked questions about their HPV vaccination history, including number of doses, age and grade in school when vaccinated. Vaccination was verified using school records, health facility records, or vaccination cards. (medRxiv 10.64898/2026.06.23.26355877)

Participant medical records were reviewed to obtain clinical data including age at HIV diagnosis, perinatal acquisition, age at ART initiation, most recent CD4 count (and date), and most recent viral load (and date).

### Specimen collection and HPV testing

After the interview, participants were given instructions to self-collect a vaginal sample using a dry swab and to place it in a tube containing Specimen Transport Medium (STM); swabs were processed in the laboratory as previously described [7]. Swab specimens were tested for 28 HPV types at the UB laboratory using Anyplex II HPV28 which detects 28 HPV types: 6, 11, 16, 18, 26, 31, 33, 35, 39, 40, 42, 43, 44, 45, 51, 52, 54, 53, 56, 58, 59, 61, 66, 68, 69, 70, 73, 82. HPV types were categorized as: any HPV (any of the 28 HPV types detected), any HR-HPV type (HPV 16/18/31/33/35/39/45/51/52/56/58/59/66/68), any LR-HPV type (HPV 6/11/26/40/42/43/44/53/54/61/69/70/73/82), 4vHPV types (HPV 6/11/16/18), HPV 16/18, HPV 6/11, non-4vHPV types (HPV 26/31/33/35/39/40/42/43/44/45/51/52/53/54/56/58/59/61/66/68/69/70/73/82), possible cross protective types (HPV 31/33/45) [20], additional types targeted by 9vHPV (HPV 31/33/45/52/58), non-4vHPV LR types (HPV 26/40/42/43/44/53/54/61/69/70/73/82), non-4vHPV/non-cross protective types (HPV types other than 6/11/16/18/31/33/45), and non-4vHPV HR types (HPV 31/33/35/39/45/51/52/56/58/59/66/68). Specimens negative for both HPV and human internal control DNA were considered inadequate and excluded from analysis (2023– 2024: 1 participant excluded, 2019–2020: 0 participants excluded). Women with ≥1 HR types detected were informed of their test results and provided with information on cervical cancer screening, available in Botswana starting at age 25.

### Statistical analysis

Demographic, behavioral and clinical covariates included age (18, 19, 20, 21, 22 years); marital status (married/living together, single); education level (part of secondary or less, secondary, vocational college or more); ever had sex (yes, no); number of sex partners in the past 12 months (0, 1, 2, ≥3); number of lifetime sex partners (0, 1, 2, 3–5, ≥6); age of current sex partner (≤22, 23–27, ≥28 years); sexual orientation (heterosexual/straight, homosexual/gay or lesbian, bisexual); condom use in the past 3 months (always, sometimes/never, no sex in the past 3 months); tobacco use (daily, weekly, never); ever pregnant (yes, no); CD4 count (<200, 200–349, 350–499, ≥500 cells/mm^3^); viral load (0–400, >400); and ART initiation age (0–4, 5–9, 10–14, ≥15 years). Pearson Chi-square test or Fisher’s exact tests were used to identify statistically significant differences (defined as *p*<0.05) in participant characteristics stratified by the study phase (2023–2024/2019–2020) among all WLHIV, WLHIV whose HIV was non-perinatally acquired (WLHIV-nPA), and WLHIV whose HIV was perinatally acquired (WLHIV-PA).

HPV prevalence is presented for all enrolled WLHIV to describe the full study population and for sexually experienced WLHIV to support interpretation of HPV prevalence in relation to sexual exposure. Because HPV is primarily sexually transmitted, vaccine-impact analyses were interpreted primarily among sexually experienced participants. HPV prevalence for each HPV type category was calculated and compared between 2023–2024 and 2019–2020 using prevalence ratios (PRs) and 95% confidence intervals (CIs) estimated using log-binomial regression approximated via Poisson models with robust variance. Covariates were selected using the 10% change-in-estimate approach when modeling non-4vHPV prevalence: any variable whose removal changed the PR for study phase by less than 10% was excluded.[29]

When multiple covariate combinations met this threshold, the final model was selected based on the lowest Akaike Information Criterion (AIC). The covariates that were retained in the final model include age, lifetime number of sex partners, condom use, and tobacco use; because the method for HPV transmission is the same regardless of type, these covariates were included in models for all HPV categories. Analyses were conducted for the full sample and stratified by perinatal acquisition of HIV (non-PA and PA) to explore differences in HPV prevalence patterns and vaccine impact between groups. Additionally, type-specific prevalence and the proportion of participants who had ≥2 and ≥5 types detected were evaluated, overall and by perinatal acquisition status. All analyses were conducted in R (version 4.4.2; R Core Team 2024). All R packages used are listed in Supplemental Table 1.

### Ethics approval and consent to participate

This study was determined to be human subjects research by CDC and was approved by the UB, Botswana MoH, and CDC Institutional Review Boards. Informed consent was obtained from all participants prior to data collection, and all methods were carried out in accordance with relevant guidelines and regulations.

## Results

Of the 199 WLHIV enrolled with valid HPV typing results, 122 (61.3%) were WLHIV-nPA and 77 (38.7%) were WLHIV-PA *(Table 1)*. In the 2019–2020 HPV prevalence study, 306 WLHIV were included in the study and of those, 103 (33.7%) had acquired HIV perinatally. Because 22-year-olds were first invited in 2024, a lower proportion of women in the 2023–2024 study were aged 22 years than in the 2019–2020 study among all WLHIV (4.5% vs 31.4%), among WLHIV-nPA (3.9% vs 17.5%), and among WLHIV-PA (4.9% vs 38.4%). Compared to their counterparts in 2019–2020, a lower proportion of all women in the 2023–2024 study had ≥3 sex partners in the past 12 months (6.9% vs 20.0%), had ≥6 lifetime sex partners (6.5% vs 14.1%), and had a current sex partner aged ≥28 years (22.5% versus 33.2%); findings were similar for WLHIV-nPA. Among WLHIV-PA, a higher proportion of women in 2023–2024 compared with 2019–2020 had a CD4 cell count ≥500 (87.0% vs 59.2%). Almost all WLHIV-PA and WLHIV-nPA in both time periods had viral loads ≤400 copies/mL. Among WLHIV-PA, about 10% in 2023–2024 and 15.5% in 2019–2020 started ART at age ≥15 years. Most of the women in 2023–2024 had verified receipt of ≥1 dose of HPV vaccine (WLHIV, 90.5%; WLHIV-nPA, 87.7%; WLHIV-PA, 94.8%); of those verified as vaccinated, the majority received 2 doses (74.4%). Information on participant characteristics is presented restricted to sexually experienced WLHIV in Supplemental Table 2; similar differences between 2023–2024 and 2019–2020 were observed. Nearly all sexually experienced women in 2023–2024 had verified receipt of ≥1 dose of HPV vaccine (WLHIV, 89.1%; WLHIV-nPA, 87.7%; WLHIV-PA, 92.4%), with 66% of participants in each group receiving 2 doses.

**Table 1.** Comparison of characteristics between 2019-2020 and 2023-2024 studies for women living with HIV, overall and by perinatal HIV acquisition status – Botswana, 2019–2020 and 2023–2024

|  | **WLHIV** |  |  | **WLHIV-nPA** |  |  | **WLHIV-PA** |  |  |
|  | **n (%)** |  | **p-value** | **n (%)** |  | **p-value** | **n (%)** |  | **p-value** |
| **Characteristic** | **2019–2020<br>(N=306)** | **2023–2024<br>(N=199)** |  | **2019–2020<br>(N=203)** | **2023–2024<br>(N=122)** |  | **2019–2020<br>(N=103)** | **2023–2024<br>(N=77)** |  |
|---|---|---|---|---|---|---|---|---|---|
| **Age (years)** |  |  |  |  |  |  |  |  |  |
| 18 | 22 (7.2) | 7 (3.5) | **<0.001** | 10 (4.9) | 5 (4.1) | **<0.001** | 12 (11.7) | 2 (2.6) | **0.003** |
| 19 | 40 (13.1) | 41 (20.6) |  | 15 (7.4) | 23 (18.9) |  | 25 (24.3) | 18 (23.4) |  |
| 20 | 55 (18.0) | 48 (24.1) |  | 37 (18.2) | 26 (21.3) |  | 18 (17.5) | 22 (28.6) |  |
| 21 | 93 (30.4) | 94 (47.2) |  | 63 (31.0) | 62 (50.8) |  | 30 (29.1) | 32 (41.6) |  |
| 22 | 96 (31.4) | 9 (4.5) |  | 78 (38.4) | 6 (4.9) |  | 18 (17.5) | 3 (3.9) |  |
| **Marital status** |  |  |  |  |  |  |  |  |  |
| Married/living together | 20 (6.5) | 21 (10.6) | 0.110 | 13 (6.4) | 18 (14.8) | **0.013** | 7 (6.8) | 3 (3.9) | 0.519* |
| Single | 286 (93.5) | 178 (89.4) |  | 190 (93.6) | 104 (85.2) |  | 96 (93.2) | 74 (96.1) |  |
| **Education** |  |  |  |  |  |  |  |  |  |
| Part of Secondary or less | 100 (32.7) | 68 (34.2) | 0.092 | 68 (33.5) | 45 (36.9) | 0.662 | 32 (31.1) | 23 (29.9) | 0.050 |
| Secondary | 120 (39.2) | 61 (30.7) |  | 80 (39.4) | 42 (34.4) |  | 40 (38.8) | 19 (24.7) |  |
| Vocational college or more | 86 (28.1) | 70 (35.2) |  | 55 (27.1) | 35 (28.7) |  | 31 (30.1) | 35 (45.5) |  |
| **Ever had sex** |  |  |  |  |  |  |  |  |  |
| Yes | 265 (86.6) | 175 (87.9) | 0.646 | 200 (98.5) | 122 (100) | 0.294* | 65 (63.1) | 53 (68.8) | 0.390 |
| No | 41 (13.4) | 24 (12.1) |  | 3 (1.5) | 0 (0) |  | 38 (36.9) | 24 (31.2) |  |
| **Number of sex partners, past 12 months<sup>a</sup>** |  |  |  |  |  |  |  |  |  |
| 0–1 | 149 (56.2) | 131 (74.9) | **<0.001** | 107 (53.5) | 91 (74.6) | **<0.001** | 42 (64.6) | 40 (75.5) | 0.11 |
| 2 | 63 (23.8) | 32 (18.3) |  | 50 (25.0) | 21 (17.2) |  | 13 (20.0) | 11 (20.8) |  |
| ≥3 | 53(20.0) | 12(6.9) |  | 43 (21.5) | 10 (8.2) |  | 10 (15.4) | 2 (3.8) |  |
| **Lifetime number of sex partners** |  |  |  |  |  |  |  |  |  |
| 0 | 41 (13.4) | 24 (12.1) | **0.024** | 3 (1.5) | 0 (0) | **0.006**\* | 38 (36.9) | 24 (31.2) | 0.411* |
| 1 | 44 (14.4) | 43 (21.6) |  | 24 (11.8) | 28 (23.0) |  | 20 (19.4) | 15 (19.5) |  |
| 2 | 52 (17.0) | 28 (14.1) |  | 34 (16.7) | 19 (15.6) |  | 18 (17.5) | 9 (11.7) |  |
| 3–5 | 126 (41.2) | 91 (45.7) |  | 103 (50.7) | 65 (53.3) |  | 23 (22.3) | 26 (33.8) |  |
| ≥6 | 43 (14.1) | 13 (6.5) |  | 39 (19.2) | 10 (8.2) |  | 4 (3.9) | 3 (3.9) |  |
| **Age of current sex partner (years)<sup>a</sup>** |  |  |  |  |  |  |  |  |  |
| ≤22 | 57(21.5) | 55 (31.8) | **0.015** | 38 (19.0) | 35 (28.9) | 0.060 | 19 (29.2) | 20 (38.5) | 0.37 |
| 23-27 | 120(45.3) | 79 (45.7) |  | 87 (43.5) | 53 (43.8) |  | 33 (50.8) | 26 (50.0) |  |
| ≥28 | 88(33.2) | 39 (22.5) |  | 75 (37.5) | 33 (27.3) |  | 13 (20.0) | 6 (11.5) |  |
| **Sexual orientation** |  |  |  |  |  |  |  |  |  |
| Heterosexual/straight | 300 (98.0) | 196 (98.5) | >0.999* | 198 (97.5) | 119 (97.5) |  | 102 (99.0) | 77 (100) |  |
| Homosexual/gay or lesbian | 2 (0.7) | 1 (0.5) |  | 1 (0.5) | 1 (0.8) | >0.999* | 1 (1.0) | 0 (0) | >0.999* |
| Bisexual | 4 (1.3) | 2 (1.0) |  | 4 (2.0) | 2 (1.6) |  | 0 (0) | 0 (0) |  |
| **Condom use in past 3 months<sup>a</sup>** |  |  |  |  |  |  |  |  |  |
| Always | 155 (58.5) | 84 (48.0) | **0.005** | 107 (53.5) | 54 (44.3) | **0.004** | 48 (73.8) | 30 (56.6) |  |
| Sometimes/Never | 88 (33.2) | 59 (33.7) |  | 76 (38.0) | 42 (34.4) |  | 12 (18.5) | 17 (32.1) | 0.157* |
| No sex past 3 months | 22 (8.3) | 32 (18.3) |  | 17 (8.5) | 26 (21.3) |  | 5 (7.7) | 6 (11.3) |  |
| **Tobacco use** |  |  |  |  |  |  |  |  |  |
| Daily | 1 (0.3) | 4 (2.0) | 0.074* | 1 (0.5) | 3 (2.5) | 0.079* | 0 (0.0) | 1 (1.3) | 0.761* |
| Weekly | 4 (1.3) | 5 (2.5) |  | 2 (1.0) | 4 (3.3) |  | 2 (1.9) | 1 (1.3) |  |
| Never | 301 (98.4) | 190 (95.5) |  | 200 (98.5) | 115 (94.3) |  | 101 (98.1) | 75 (97.4) |  |
| **Pregnant ever** |  |  |  |  |  |  |  |  |  |
| Yes | 122 (39.9) | 82 (41.2) | 0.715 | 103 (50.7) | 67 (54.9) | 0.465 | 19 (18.4) | 15 (19.5) | 0.727 |
| No | 184 (60.1) | 117 (58.8) |  | 100 (49.3) | 55 (45.1) |  | 84 (81.6) | 62 (80.5) |  |
| **CD4 count (cells/mm<sup>3</sup>)** |  |  |  |  |  |  |  |  |  |
| <200 | 9 (3.0) | 5 (2.5) | 0.144 | 5 (2.5) | 5 (4.1) | 0.645* | 4 (3.9) | 0 (0) | **<0.001**\* |
| 200–349 | 45 (14.8) | 18 (9.0) |  | 32 (15.8) | 16 (13.1) |  | 13 (12.6) | 2 (2.6) |  |
| 350–499 | 64 (21.0) | 36 (18.1) |  | 39 (19.3) | 28 (23.0) |  | 25 (24.3) | 8 (10.4) |  |
| ≥500 | 187 (61.3) | 140 (70.4) |  | 126 (62.4) | 73 (59.8) |  | 61 (59.2) | 67 (87.0) |  |
| **Viral load (copies/mL)** <sup>b</sup> |  |  |  |  |  |  |  |  |  |
| 0–400 | 283 (94.6) | 191 (96.0) | 0.478 | 189 (95.9) | 117 (95.9) | >0.999* | 94 (92.2) | 74 (96.1) | 0.354* |
| >400 | 16 (5.4) | 8 (4.0) |  | 8 (4.1) | 5 (4.2) |  | 8 (7.8) | 3 (3.9) |  |
| **Age of ART initiation (years)** |  |  |  |  |  |  |  |  |  |
| 0–4 | 12 (3.9) | 23 (12.0) | **0.001** | 0 (0) | 0 (0) | NA | 12 (11.7) | 23 (32.9) | **0.002** |
| 5–9 | 47 (15.4) | 19 (9.9) |  | 0 (0) | 0 (0) |  | 47 (45.6) | 19 (27.1) |  |
| 10–14 | 28 (9.2) | 21 (11.0) |  | 0 (0) | 0 (0) |  | 28 (27.2) | 21 (30.0) |  |
| ≥15 | 219 (71.6) | 128 (67.0) |  | 203 (100) | 121 (100) |  | 16 (15.5) | 7 (10.0) |  |
| **HPV vaccination, ≥1 dose (probable)** | 7 (2.3) |  |  | 4 (2.0) |  |  | 3 (2.9) |  |  |
| **HPV vaccination, ≥1 dose (self-reported)** |  | 195 (98.0) |  |  | 121 (99.2) |  |  | 74 (96.1) |  |
| **Verified number of doses** |  |  |  |  |  |  |  |  |  |
| 0 doses |  | 1 (0.5) |  |  | 0 (0) |  |  | 1 (1.3) |  |
| 1 dose |  | 26 (13.1) |  |  | 15 (12.3) |  |  | 11 (14.3) |  |
| 2 doses |  | 134 (67.3) |  |  | 81 (66.4) |  |  | 53 (68.8) |  |
| 3 doses |  | 20 (10.1) |  |  | 11 (9.0) |  |  | 9 (11.7) |  |
| Not verified |  | 18 (9.0) |  |  | 15 (12.3) |  |  | 3 (3.9) |  |

Abbreviations: WLHIV, women living with HIV; WLHIV-nPA, women living with HIV whose HIV was non-perinatally acquired; WLHIV-PA, women living with HIV whose HIV was perinatally acquired.
NA: One or more cells were empty (or all in one category); therefore, Chi-square/Fisher’s exact test could not be calculated.
\*Indicates p-value computed using Fisher’s exact test; otherwise, the Chi-square test was used.
<sup>a</sup> Restricted to sexually experienced women.
<sup>b</sup> In the 2019–2020 study, most participants (n=193; 125 WLHIV-nPA, 68 WLHIV-PA) with viral loads <400 did not have a numeric value for viral load. In the 2023–2024 study, 115 WLHIV (112 WLHIV-nPA, 3 WLHIV-PA) had a viral load <200 copies/mL and 2 WLHIV (both WLHIV-nPA) had a viral load of 200–400 copies/mL.

Among WLHIV, 4vHPV-type prevalence was lower in 2023–2024 than 2019–2020 (6.5% vs 34.3%) while non-4vHPV-type prevalence was comparable (83.4% vs 80.1%). (Table 2) Similarly, among sexually experienced WLHIV, 4vHPV-type prevalence was 80% lower in 2023–2024 than 2019–2020 (7.4% vs 37.4%; aPR [95% CI]: 0.20 [0.12, 0.36]). Lower prevalence was observed for both HPV 16/18 and HPV 6/11. Prevalence was also lower for HPV 31/33/45, although differences were not statistically significant (22.3% vs 30.2%; aPR [95% CI]: 0.77 [0.54, 1.08]). Non-4vHPV-type prevalence was comparable in the two studies (85.1% vs 84.9%; aPR [95% CI]: 1.02 [0.94, 1.11]). No substantial differences between studies were observed for prevalence of any HPV, HR-HPV, LR-HPV, non-4vHPV HR-HPV, non-4vHPV, LR-HPV, or non-4vHPV types excluding HPV 31/33/45 (range of aPRs: 0.99–1.08).

**Table 2.** HPV prevalence among women living with HIV, overall and restricted to sexually experienced, Botswana 2019–2020 and 2023– 2024

|  | **All WLHIV** |  | **Sexually experienced WLHIV** |  |  |  |
|  | **n (%)** |  | **n (%)** |  | **Prevalence ratio (95% CI)** |  |
| **HPV category** | **2019–2020<br>(N=306)** | **2023–2024<br>(N=199)** | **2019–2020<br>(N=265)** | **2023–2024<br>(N=175)** | **Unadjusted<br>(ref = 2019–2020)** | **Adjusted<sup>a</sup><br>(ref = 2019–2020)** |
|---|---|---|---|---|---|---|
| **Any HPV** | 253 (82.7) | 166 (83.4) | 232 (87.5) | 149 (85.1) | 0.97 (0.9, 1.05) | 0.99 (0.91, 1.07) |
| **HR-HPV** | 223 (72.9) | 147 (73.9) | 207 (78.1) | 135 (77.1) | 0.99 (0.89, 1.09) | 1.01 (0.91, 1.12) |
| **LR-HPV** | 187 (61.1) | 124 (62.3) | 174 (65.7) | 115 (65.7) | 1.00 (0.87, 1.15) | 1.02 (0.89, 1.18) |
| **4vHPV types** | 105 (34.3) | 13 (6.5) | 99 (37.4) | 13 (7.4) | 0.20 (0.12-0.34) | **0.20 (0.12-0.36)** |
| HPV 16/18 | 75 (24.5) | 10 (5.0) | 69 (26.0) | 10 (5.7) | 0.22 (0.12-0.41) | **0.22 (0.12, 0.43)** |
| HPV 6/11 | 47 (15.4) | 3 (1.5) | 47 (17.7) | 3 (1.7) | 0.10 (0.03-0.31) | **0.10 (0.03-0.32)** |
| **Non-4vHPV types** | 245 (80.1) | 166 (83.4) | 225 (84.9) | 149 (85.1) | 1.00 (0.93-1.09) | 1.02 (0.94-1.11) |
| HPV 31/33/45 | 84 (27.5) | 43 (21.6) | 80 (30.2) | 39 (22.3) | 0.74 (0.53-1.03) | 0.77 (0.54-1.08) |
| HPV 31/33/45/52/58 | 136 (44.4) | 87 (43.7) | 130 (49.1) | 79 (45.1) | 0.92 (0.75-1.13) | 0.92 (0.75-1.13) |
| Non-4vHPV HR-HPV types | 212 (69.3) | 145 (72.9) | 199 (75.1) | 133 (76.0) | 1.01 (0.91-1.13) | 1.03 (0.92-1.15) |
| Non-4vHPV LR-HPV types | 175 (57.2) | 122 (61.3) | 162 (61.1) | 113 (64.6) | 1.06 (0.91, 1.22) | 1.08 (0.93, 1.25) |
| Non-4vHPV types excluding 31/33/45 | 233 (76.1) | 161 (80.9) | 214 (80.8) | 147 (84.0) | 1.04 (0.95, 1.14) | 1.05 (0.96, 1.15) |

<sup>a</sup> Adjusted for age, condom use, tobacco use, lifetime number of sex partners.
Bold text indicates 95% confidence interval does not include 1.00.
Abbreviations: WLHIV, women living with HIV; LR, low risk; HR, high risk; 4vHPV, quadrivalent vaccine

Similar findings were observed among WLHIV-nPA and WLHIV-PA as were observed among WLHIV overall; 4vHPV-type prevalence was lower in 2023–2024 than 2019–2020 overall and restricted to those sexually experienced while non-4vHPV-type prevalence remained stable. (Table 3) Among sexually experienced women, 4vHPV-type prevalence was 70% lower in 2023– 2024 than 2019–2020 among WLHIV-nPA (9.8% vs 36.0%; aPR [95% CI]: 0.30 [0.16, 0.53]) and 96% lower among WLHIV-PA (1.9% vs 41.5%; aPR [95% CI]: 0.04 [0.01, 0.32]). Over 80% of WLHIV-nPA and WLHIV-PA were positive for non-4vHPV types, and prevalence was comparable in the two studies (aPR [95% CI] among WLHIV-nPA: 1.04 [0.95, 1.14]; aPR [95% CI] among WLHIV-PA: 1.00 [0.85, 1.19]). Smaller, non-statistically significant prevalence differences were observed for HPV 31/33/45 (20% lower among WLHIV-nPA, 35% lower among WLHIV-PA).

**Table 3.** HPV prevalence among women with living HIV by perinatal HIV acquisition status, overall and restricted to sexually experienced, Botswana, 2019–2020 and 2023–2024

|  | **WLHIV-nPA** |  |  |  |  |  | **WLHIV-PA** |  |  |  |  |  |
|  | **All women** |  | **Sexually experienced women** |  |  |  | **All women** |  | **Sexually experienced women** |  |  |  |
|  | **n (%)** |  | **n (%)** |  | **Prevalence ratio (95% CI)** |  | **n (%)** |  | **n (%)** |  | **Prevalence ratio (95% CI)** |  |
| **HPV category** | **2019–2020<br>(N=203)** | **2023–2024<br>(N=122)** | **2019–2020<br>(N=200)** | **2023–2024<br>(N=122)** | **Unadjusted<br>(ref = 2019–2020)** | **Adjusted<br>(ref = 2019–2020)** | **2019–2020<br>(N=103)** | **2023–2024<br>(N=77)** | **2019–2020<br>(N=65)** | **2023–2024<br>(N=53)** | **Unadjusted<br>(ref = 2019–2020)** | **Adjusted<br>(ref = 2019–2020)** |
|---|---|---|---|---|---|---|---|---|---|---|---|---|
| **Any HPV** | 180 (88.7) | 106 (86.9) | 177 (88.5) | 106 (86.9) | 0.98 (0.9, 1.07) | 1.01 (0.92, 1.1) | 73 (70.9) | 60 (77.9) | 55 (84.6) | 43 (81.1) | 0.96 (0.81, 1.13) | 0.96 (0.82, 1.13) |
| **Any HR-HPV** | 162 (79.8) | 97 (79.5) | 159 (79.5) | 97 (79.5) | 1.00 (0.89, 1.12) | 1.04 (0.93, 1.17) | 61 (59.2) | 50 (64.9) | 48 (73.8) | 38 (71.7) | 0.97 (0.78, 1.21) | 0.97 (0.78, 1.2) |
| **Any LR-HPV** | 135 (66.5) | 82 (67.2) | 132 (66.0) | 82 (67.2) | 1.02 (0.87, 1.19) | 1.04 (0.89, 1.23) | 52 (50.5) | 42 (54.5) | 42 (64.6) | 33 (62.3) | 0.96 (0.73, 1.27) | 0.99 (0.75, 1.31) |
| **4vHPV types** | 74 (36.5) | 12 (9.8) | 72 (36.0) | 12 (9.8) | 0.27 (0.15-0.48) | **0.30 (0.16-0.53)** | 31 (30.1) | 1 (1.3) | 27 (41.5) | 1 (1.9) | 0.05 (0.01-0.32) | **0.04 (0.01-0.32)** |
| HPV16/18 | 52 (25.6) | 9 (7.4) | 50 (25.0) | 9 (7.4) | 0.30 (0.15-0.58) | **0.33 (0.16-0.66)** | 23 (22.3) | 1 (1.3) | 19 (29.2) | 1 (1.9) | 0.06 (0.01-0.47) | **0.06 (0.01-0.46)** |
| HPV6/11 | 33 (16.3) | 3 (2.5) | 33 (16.5) | 3 (2.5) | 0.15 (0.05-0.48) | **0.16 (0.05-0.51)** | 14 (13.6) | 0 (0) | 14 (21.5) | 0 (0) | NA | **NA** |
| **Non-4vHPV types** | 175 (86.2) | 106 (86.9) | 172 (86.0) | 106 (86.9) | 1.01 (0.92-1.10) | 1.04 (0.95-1.14) | 70 (68.0) | 60 (77.9) | 53 (81.5) | 43 (81.1) | 1.00 (0.84-1.18) | 1.00 (0.85-1.19) |
| HPV 31/33/45 | 64 (31.5) | 30 (24.6) | 63 (31.5) | 30 (24.6) | 0.78 (0.54-1.13) | 0.80 (0.54-1.19) | 20 (19.4) | 13 (16.9) | 17 (26.2) | 9 (17.0) | 0.65 (0.32-1.34) | 0.65 (0.32-1.32) |
| HPV 31/33/45/52/58 | 106 (52.2) | 57 (46.7) | 104 (52.0) | 57 (46.7) | 0.90 (0.71-1.13) | 0.87 (0.69-1.11) | 30 (29.1) | 30 (39.0) | 26 (40.0) | 22 (41.5) | 1.04 (0.67-1.61) | 1.09 (0.72-1.67) |
| Non-4vHPV HR-HPV types | 156 (76.8) | 95 (77.9) | 153 (76.5) | 95 (77.9) | 1.02 (0.90-1.15) | 1.05 (0.93-1.19) | 56 (54.4) | 50 (64.9) | 46 (70.8) | 38 (71.7) | 1.01 (0.80-1.28) | 1.01 (0.80-1.26) |
| Non-4vHPV LR-HPV types | 127 (62.6) | 80 (65.6) | 124 (62.0) | 80 (65.6) | 1.06 (0.89, 1.25) | 1.08 (0.9, 1.28) | 48 (46.6) | 42 (54.5) | 38 (58.5) | 33 (62.3) | 1.07 (0.79-1.43) | 1.11 (0.82-1.49) |
| Non-4vHPV types excluding 31/33/45 | 167 (82.3) | 105 (86.1) | 164 (82.0) | 105 (86.1) | 1.05 (0.95-1.16) | 1.07 (0.97-1.18) | 66 (64.1) | 56 (72.7) | 50 (76.9) | 42 (79.2) | 1.03 (0.85, 1.25) | 1.03 (0.85, 1.24) |

Abbreviations: WLHIV-nPA, women living with HIV whose HIV was non-perinatally acquired; WLHIV-PA, women living with HIV whose HIV was perinatally acquired; CI, confidence intervals; PR, prevalence ratio.
Adjusted for: Age, condom use, tobacco use, lifetime number of sex partners.
NA, unstable estimate due to sparse data.
Bold text indicates 95% confidence interval does not include 1.00.
.

Regarding individual HPV types, prevalence was significantly lower in 2023–2024 than 2019– 2020 among sexually experienced WLHIV for HPV 6, 11, 16, 18, and 31; HPV 51 and 59 prevalences were higher in 2023–2024. (Figure) By perinatal acquisition status, prevalences of HPV 6, 11, 16, 18, and 31 were significantly lower and HPV 51 was higher in 2023–2024 than 2019–2020 among WLHIV-nPA, and among WLHIV-PA, prevalences of HPV 6, 16, and 18 were significantly lower in 2023–2024. Among 149 sexually experienced WLHIV who had any HPV type detected, 126 (85%) had ≥2 HPV types detected, and 46 (31%) had ≥5 HPV types detected. The proportions with ≥2 and ≥5 types detected were comparable among WLHIV-nPA and WLHIV-PA (data not shown).

**Figure.**
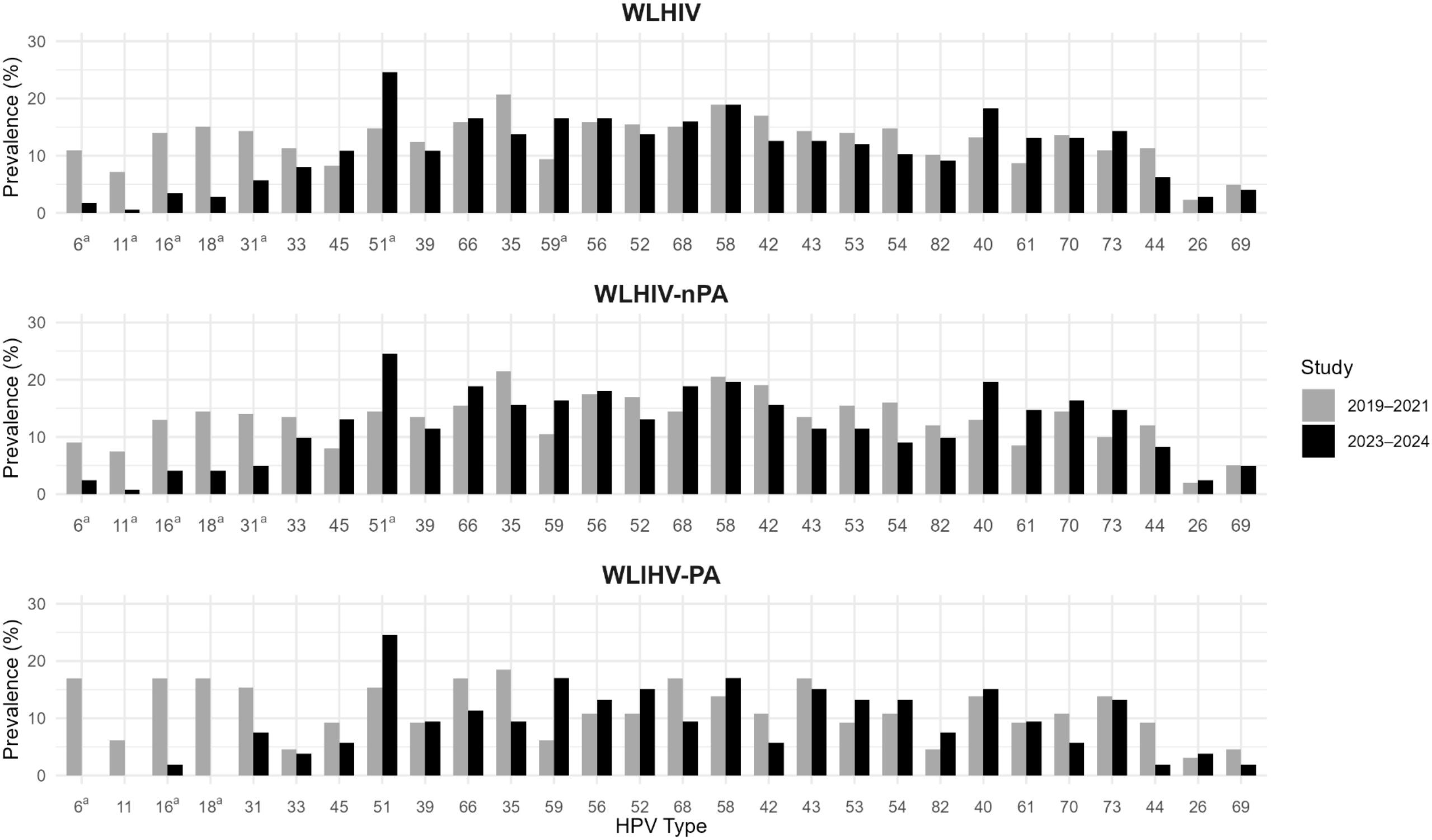
Type-specific HPV prevalence among sexually experienced women living with HIV by perinatal HIV acquisition status, Botswana, 2019–2020 and 2023–2024 Abbreviations: WLHIV-nPA, women living with HIV whose HIV was non-perinatally acquired; WLHIV-PA, women living with HIV whose HIV was perinatally acquired ^a^ Statistically significant difference in prevalence in 2023–2024 compared to 2019–2020 (*p*<0.05 from Chi square or Fisher’s exact test)

## Discussion

To our knowledge, this study in Botswana is the first study to assess the impact of a high coverage, 2-dose national quadrivalent HPV vaccination program among young WLHIV. Compared with the mainly unvaccinated WLHIV in the 2019–2020 study, we observed reductions of 78–90% in the prevalence of vaccine targeted types, including all 4vHPV types, HPV16/18, and HPV6/11, in 2023–2024 consistent with impact of the HPV vaccination program on women with HIV. We observed high impact among both WLHIV-nPA, who received HPV vaccine before acquiring HIV, when their immune status was presumed to be unimpaired, and WLHIV-PA, who received HPV vaccine while already living with HIV.

Our finding of an 80% reduction in 4vHPV-type prevalence among sexually experienced WLHIV, after adjusting for sexual behaviors, demonstrates strong impact of the vaccination program comparable to impact observed among women without HIV in other studies [30]. In a separate report, we found that women without HIV recruited from University of Botswana as part of the same study had an adjusted vaccine impact of 91%. (personal communication) Notably, the women in the 2023–2024 study were vaccinated as adolescents, before most would have been exposed to HPV through sex, and 8–9 years before participating in this study. Overall, non-4vHPV-type prevalence was high and comparable between the WLHIV in the 2023–2024 and 2019–2020 studies, indicating sustained exposure to HPV; this suggests that changes in sexual behavior likely did not contribute to the lower 4vHPV prevalence among the predominantly vaccinated cohort.

While this study found evidence of vaccine impact among both WLHIV-nPA and WLHIV-PA, the point estimates suggested stronger impact among the WLHIV-PA than WLHIV-nPA (i.e., 96% and 70% decrease), although a formal statistical comparison of these estimates was not performed and confidence intervals overlapped. This study was not powered to assess vaccine impact by WLHIV subgroup; the number of WLHIV-PA is smaller than WLHIV-nPA in this study, and the confidence intervals for the aPR estimates are wide. Most previous studies have not evaluated HPV vaccine impact among both groups of WLHIV, although one recent study demonstrated vaccine impact in South Africa among 17–18-year-olds with approximately 1/3 having acquired HIV perinatally [26]. If vaccine impact is truly greater among WLHIV-PA, as suggested by the aPR estimates, this would be surprising, as these individuals were HIV-positive at the time of HPV vaccination and might be expected to have poorer immune response to vaccination. [19] While most women in both groups were vaccinated, the proportion who had vaccination status verified was lower in WLHIV-nPA; if most of those with unverified vaccination were actually unvaccinated, a lower vaccination coverage could explain the lower vaccine impact point estimate observed in WLHIV-nPA.

Vaccine-related research among WLHIV has largely focused on immunologic outcomes, such as seroconversion after vaccination, rather than vaccine impact, efficacy, and effectiveness. [20, 31] Following vaccination, a high percentage of WLHIV seroconvert to vaccine-type HPV, although there is evidence conversion and antibody titers may vary by clinical markers, such as HIV viral load and CD4 count, with lower levels of antibody correlated with higher viral load and lower CD4 count [31, 32]. While we do not have measures of immune status at the time of vaccination, the participants in both the 2023–2024 and 2019–2020 studies reflect a population of WLHIV where most women are virally suppressed and have CD4 counts >350 cells/mm^3^. In a sub-study of the 2023–2024 study conducted in Botswana, we demonstrated high seroprevalence among vaccinated WLHIV-nPA and WLHIV-PA, although geometric mean antibody concentrations for all HPV vaccine types were lower among WLHIV-PA than WLHIV-nPA. (personal communication) The high percent of WLHIV with HPV antibody detection 8–9 years after vaccination in adolescence further supports the dramatic vaccine impact observed in this study.

Evidence of cross protection against non-vaccine types in women without HIV has been previously reported [33]. In our study, the prevalence of HPV31/33/45 was lower in 2023–2024 than in 2019–2020 among WLHIV, although this did not reach statistical significance; in a companion report among women without HIV, HPV 31/33/45 prevalence was 59% lower in 2023–2024 vs. 2019–2020, a difference that was statistically significant. (personal communication) In an unadjusted analysis of individual HPV types, we found that HPV31 prevalence was significantly lower in 2023–2024 than 2019–2020 among WLHIV and among WLHIV-nPA; cross-protection against this HPV type has been most consistently identified [30]. A similar observation was made in a South African study that reported significant reductions of HPV 31 and HPV 45 after introduction of bivalent HPV vaccination suggesting cross-protection among adolescents with and without HIV [27].

Despite impact of vaccination on 4vHPV-type prevalence in this study, prevalences of any HPV and HR-HPV remained high in 2023–2024. This has been found in vaccine impact studies in different populations [27, 34]. We noted that, among sexually experienced WLHIV with any HPV type, 85% had multiple HPV types detected. There is evidence that the presence of HIV is a strong predictor of HPV infection including multiple HPV infections [35–37]. Compared to women without HIV, WLHIV also take longer to clear their infections [38]. These findings highlight an increased risk and vulnerability of WLHIV to HPV acquisition and persistence and a greater need to strengthen screening of WLHIV as a key strategy, in addition to vaccination, for cervical cancer prevention in high HIV burden settings.

Our study had limitations. The study was powered to evaluate vaccine impact among WLHIV but was not designed or powered to assess differences in vaccine impact between WLHIV-PA and WLHIV-nPA. However, the reductions in vaccine-targeted HPV types across groups suggests strong vaccine impact regardless of perinatal acquisition status. Second, there was uncertainty regarding perinatally acquired HIV status, which could have resulted in misclassification. In the 2023–2024 study, we used perinatal acquired status as recorded in medical charts, but some women in this group had surprisingly late initiation of ART. Third, we did not know CD4 count or viral load at the time of vaccination for WLHIV-PA, limiting our ability to characterize this sub population and allow comparison to other studies that evaluated immune response according to those parameters. Finally, guidelines for viral load suppression changed between the two time periods leading to different information being recorded in charts; the information in 2019–2020 charts was not granular enough to identify women who meet the current guidelines of viral suppression (<200). In the 2023–2024 study, very few women had a viral load between 200 and 400.

Notwithstanding these limitations, an important strength of our study is that this is the first report of 4vHPV vaccine impact on prevalent HPV in WLHIV, providing valuable insights toward prevention of HPV-associated diseases. Also, we were able to recruit WLHIV from similar settings as the 2019–2020 study and using the same methods and procedures to interview and conduct HPV testing. This led to comparability of the 2023–2024 and 2019–2020 populations thus supporting internal validity of the study. To account for behavioral changes that might have occurred, our HPV prevalence estimates were similarly adjusted for relevant participant characteristics. Importantly, obtaining an unvaccinated baseline HPV prevalence before conducting the 2023–2024 study provided the opportunity to estimate the overall impact of a 2-dose vaccination program against vaccine-targeted HPV types in WLHIV in Botswana. This was further enhanced by our ability to verify self-reported vaccination status including the number of doses received through documented information at the time of vaccination either at a local health facility or primary school attended.

## Conclusion

Our study provides evidence of strong vaccine impact among young WLHIV following implementation of a high coverage national HPV vaccination program in Botswana. We provide data for both WLHIV-PA and WLHIV-nPA. These data can support further vaccine introductions in LMICs. As of 2026, only 36 of 47 countries in the African region had introduced HPV vaccination into routine immunization programs, with just seven of these achieving 90% vaccination coverage in 2025 [39]. To attain the WHO commitment of eliminating cervical cancer as a public health problem, it is critical that HPV vaccination programs are sustainable, affordable, and accessible to young women with and without HIV. While questions remain about the optimal HPV vaccination schedule for WLHIV [19, 40], our study provides evidence of a large reduction in HPV vaccine-type prevalence after introduction of a 2-dose HPV vaccination program that should lead to future reductions in cervical cancer in Botswana.

## Data Availability

All data produced in the present study are available upon reasonable request to the authors

## Acknowledgements

Krystle Love, Kagiso Ndlovu, Malebogo Masono, Maitumelo Mosole, Sibongile Phiri

## Disclaimer

The findings and conclusions in this report are those of the authors and do not necessarily represent the views of the US Centers for Disease Control and Prevention.

## Data

Anonymised data from this study are available on request from the corresponding author.

---

**Supplemental Table 1.** R packages used for data management and statistical analyses

| **Package (version)** | **Authors** | **Year** |
|---|---|---|
| car (v. 3.1.3) | Fox and Weisberg | 2019 |
| emmeans (v. 2.0.3) | Lenth and Piaskowski | 2026 |
| gtsummary (v. 2.2.0) | Sjoberg et al. | 2021 |
| janitor (v. 2.2.1) | Firke | 2024 |
| labelled (v. 2.16.0) | Larmarange | 2025 |
| lmtest (v. 0.9.40) | Zeileis and Hothorn | 2002 |
| logbin (v. 2.0.6) | Donoghoe | 2025 |
| MASS (v. 7.3.65) | Venables and Ripley | 2002 |
| sandwich (v. 3.1.1) | Zeileis et al. | 2020 |
| tidyverse (v. 2.0.0) | Wickham et al. | 2019 |

**Supplemental Table 2.**
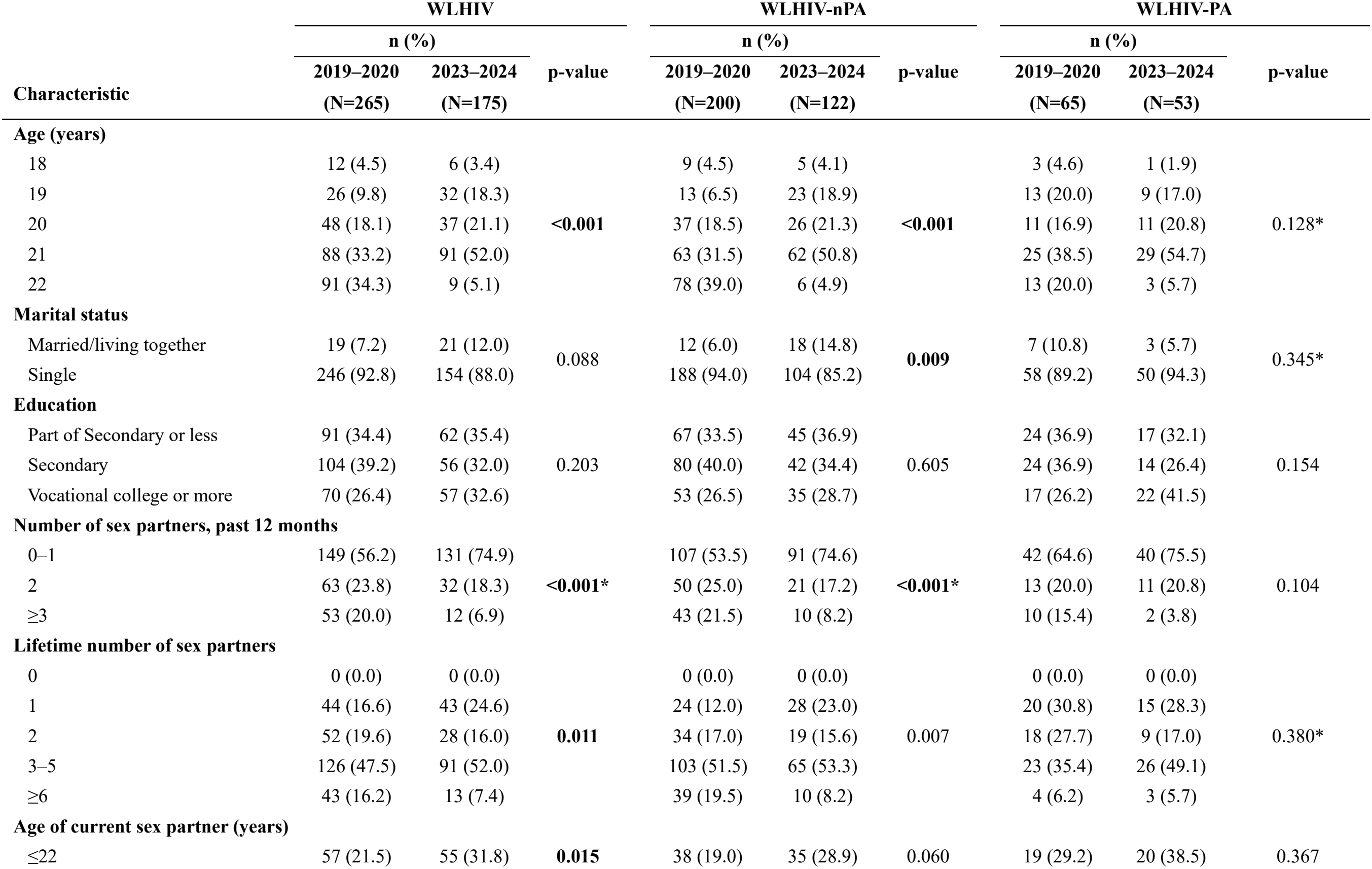
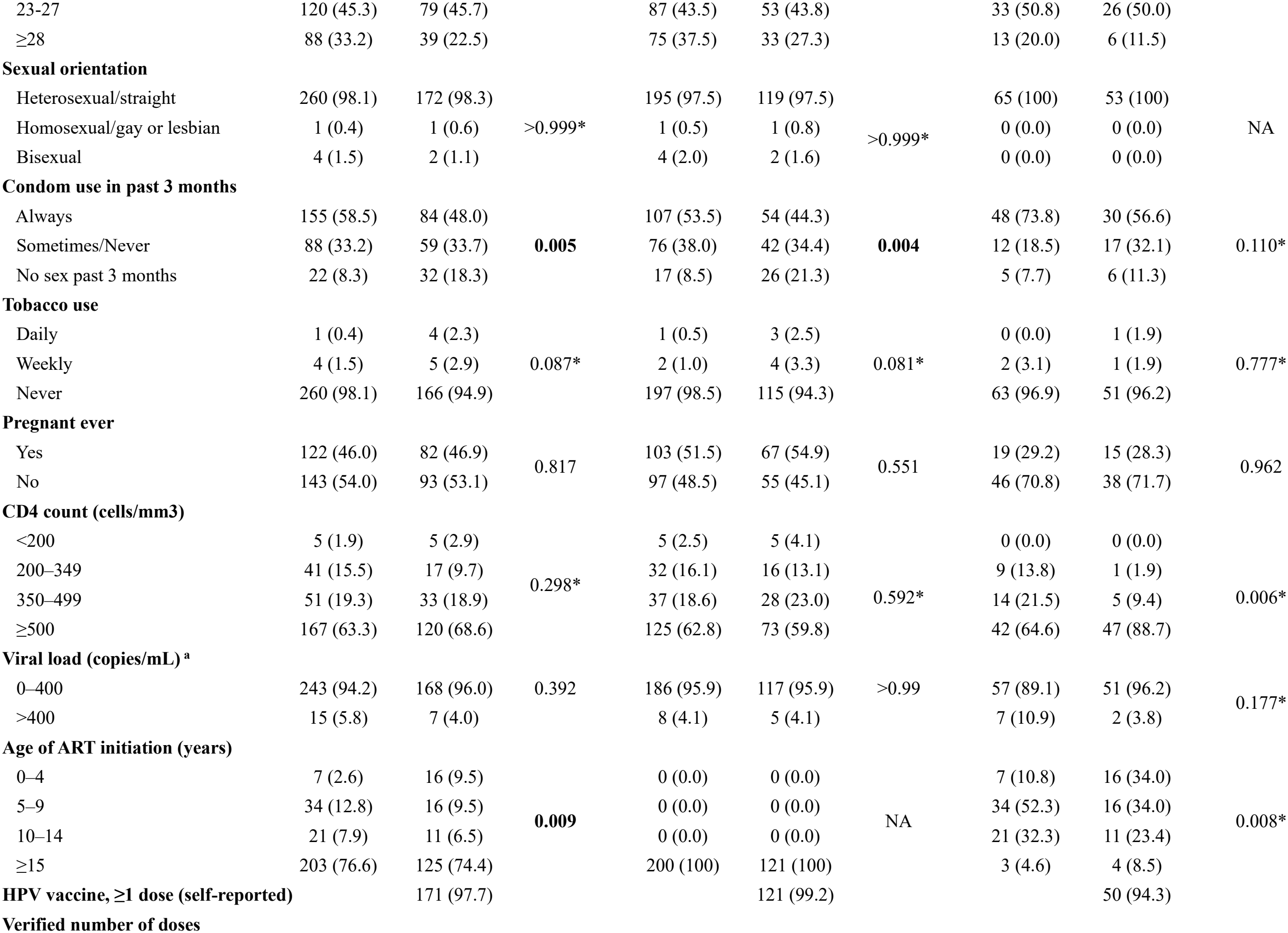
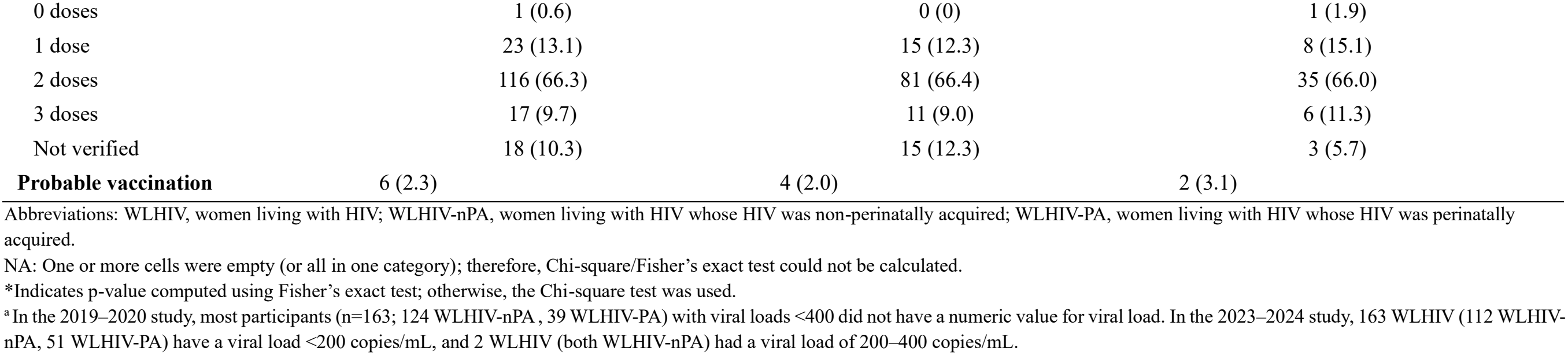
Comparison of characteristics between 2019-2020 and 2023-2024 studies for sexually experienced women living with HIV, overall and by perinatal HIV acquisition status

|  | **WLHIV** |  |  | **WLHIV-nPA** |  |  | **WLHIV-PA** |  |  |
|  | **n (%)** |  | **p-value** | **n (%)** |  | **p-value** | **n (%)** |  | **p-value** |
| **Characteristic** | **2019–2020<br>(N=265)** | **2023–2024<br>(N=175)** |  | **2019–2020<br>(N=200)** | **2023–2024<br>(N=122)** |  | **2019–2020<br>(N=65)** | **2023–2024<br>(N=53)** |  |
|---|---|---|---|---|---|---|---|---|---|
| **Age (years)** |  |  |  |  |  |  |  |  |  |
| 18 | 12 (4.5) | 6 (3.4) | **<0.001** | 9 (4.5) | 5 (4.1) | **<0.001** | 3 (4.6) | 1 (1.9) | 0.128* |
| 19 | 26 (9.8) | 32 (18.3) |  | 13 (6.5) | 23 (18.9) |  | 13 (20.0) | 9 (17.0) |  |
| 20 | 48 (18.1) | 37 (21.1) |  | 37 (18.5) | 26 (21.3) |  | 11 (16.9) | 11 (20.8) |  |
| 21 | 88 (33.2) | 91 (52.0) |  | 63 (31.5) | 62 (50.8) |  | 25 (38.5) | 29 (54.7) |  |
| 22 | 91 (34.3) | 9 (5.1) |  | 78 (39.0) | 6 (4.9) |  | 13 (20.0) | 3 (5.7) |  |
| **Marital status** |  |  |  |  |  |  |  |  |  |
| Married/living together | 19 (7.2) | 21 (12.0) | 0.088 | 12 (6.0) | 18 (14.8) | **0.009** | 7 (10.8) | 3 (5.7) | 0.345* |
| Single | 246 (92.8) | 154 (88.0) |  | 188 (94.0) | 104 (85.2) |  | 58 (89.2) | 50 (94.3) |  |
| **Education** |  |  |  |  |  |  |  |  |  |
| Part of Secondary or less | 91 (34.4) | 62 (35.4) | 0.203 | 67 (33.5) | 45 (36.9) | 0.605 | 24 (36.9) | 17 (32.1) | 0.154 |
| Secondary | 104 (39.2) | 56 (32.0) |  | 80 (40.0) | 42 (34.4) |  | 24 (36.9) | 14 (26.4) |  |
| Vocational college or more | 70 (26.4) | 57 (32.6) |  | 53 (26.5) | 35 (28.7) |  | 17 (26.2) | 22 (41.5) |  |
| **Number of sex partners, past 12 months** |  |  |  |  |  |  |  |  |  |
| 0–1 | 149 (56.2) | 131 (74.9) | **<0.001\*** | 107 (53.5) | 91 (74.6) | **<0.001\*** | 42 (64.6) | 40 (75.5) | 0.104 |
| 2 | 63 (23.8) | 32 (18.3) |  | 50 (25.0) | 21 (17.2) |  | 13 (20.0) | 11 (20.8) |  |
| ≥3 | 53 (20.0) | 12 (6.9) |  | 43 (21.5) | 10 (8.2) |  | 10 (15.4) | 2 (3.8) |  |
| **Lifetime number of sex partners** |  |  |  |  |  |  |  |  |  |
| 0 | 0 (0.0) | 0 (0.0) | **0.011** | 0 (0.0) | 0 (0.0) | 0.007 | 0 (0.0) | 0 (0.0) | 0.380* |
| 1 | 44 (16.6) | 43 (24.6) |  | 24 (12.0) | 28 (23.0) |  | 20 (30.8) | 15 (28.3) |  |
| 2 | 52 (19.6) | 28 (16.0) |  | 34 (17.0) | 19 (15.6) |  | 18 (27.7) | 9 (17.0) |  |
| 3–5 | 126 (47.5) | 91 (52.0) |  | 103 (51.5) | 65 (53.3) |  | 23 (35.4) | 26 (49.1) |  |
| ≥6 | 43 (16.2) | 13 (7.4) |  | 39 (19.5) | 10 (8.2) |  | 4 (6.2) | 3 (5.7) |  |
| **Age of current sex partner (years)** |  |  |  |  |  |  |  |  |  |
| ≤22 | 57 (21.5) | 55 (31.8) | **0.015** | 38 (19.0) | 35 (28.9) | 0.060 | 19 (29.2) | 20 (38.5) | 0.367 |
| 23-27 | 120 (45.3) | 79 (45.7) |  | 87 (43.5) | 53 (43.8) |  | 33 (50.8) | 26 (50.0) |  |
| ≥28 | 88 (33.2) | 39 (22.5) |  | 75 (37.5) | 33 (27.3) |  | 13 (20.0) | 6 (11.5) |  |
| **Sexual orientation** |  |  |  |  |  |  |  |  |  |
| Heterosexual/straight | 260 (98.1) | 172 (98.3) | >0.999* | 195 (97.5) | 119 (97.5) | >0.999* | 65 (100) | 53 (100) | NA |
| Homosexual/gay or lesbian | 1 (0.4) | 1 (0.6) |  | 1 (0.5) | 1 (0.8) |  | 0 (0.0) | 0 (0.0) |  |
| Bisexual | 4 (1.5) | 2 (1.1) |  | 4 (2.0) | 2 (1.6) |  | 0 (0.0) | 0 (0.0) |  |
| **Condom use in past 3 months** |  |  |  |  |  |  |  |  |  |
| Always | 155 (58.5) | 84 (48.0) | **0.005** | 107 (53.5) | 54 (44.3) | **0.004** | 48 (73.8) | 30 (56.6) | 0.110* |
| Sometimes/Never | 88 (33.2) | 59 (33.7) |  | 76 (38.0) | 42 (34.4) |  | 12 (18.5) | 17 (32.1) |  |
| No sex past 3 months | 22 (8.3) | 32 (18.3) |  | 17 (8.5) | 26 (21.3) |  | 5 (7.7) | 6 (11.3) |  |
| **Tobacco use** |  |  |  |  |  |  |  |  |  |
| Daily | 1 (0.4) | 4 (2.3) | 0.087* | 1 (0.5) | 3 (2.5) | 0.081* | 0 (0.0) | 1 (1.9) | 0.777* |
| Weekly | 4 (1.5) | 5 (2.9) |  | 2 (1.0) | 4 (3.3) |  | 2 (3.1) | 1 (1.9) |  |
| Never | 260 (98.1) | 166 (94.9) |  | 197 (98.5) | 115 (94.3) |  | 63 (96.9) | 51 (96.2) |  |
| **Pregnant ever** |  |  |  |  |  |  |  |  |  |
| Yes | 122 (46.0) | 82 (46.9) | 0.817 | 103 (51.5) | 67 (54.9) | 0.551 | 19 (29.2) | 15 (28.3) | 0.962 |
| No | 143 (54.0) | 93 (53.1) |  | 97 (48.5) | 55 (45.1) |  | 46 (70.8) | 38 (71.7) |  |
| **CD4 count (cells/mm3)** |  |  |  |  |  |  |  |  |  |
| <200 | 5 (1.9) | 5 (2.9) | 0.298* | 5 (2.5) | 5 (4.1) | 0.592* | 0 (0.0) | 0 (0.0) | 0.006* |
| 200–349 | 41 (15.5) | 17 (9.7) |  | 32 (16.1) | 16 (13.1) |  | 9 (13.8) | 1 (1.9) |  |
| 350–499 | 51 (19.3) | 33 (18.9) |  | 37 (18.6) | 28 (23.0) |  | 14 (21.5) | 5 (9.4) |  |
| ≥500 | 167 (63.3) | 120 (68.6) |  | 125 (62.8) | 73 (59.8) |  | 42 (64.6) | 47 (88.7) |  |
| **Viral load (copies/mL)<sup>a</sup>** |  |  |  |  |  |  |  |  |  |
| 0–400 | 243 (94.2) | 168 (96.0) | 0.392 | 186 (95.9) | 117 (95.9) | >0.99 | 57 (89.1) | 51 (96.2) | 0.177* |
| >400 | 15 (5.8) | 7 (4.0) |  | 8 (4.1) | 5 (4.1) |  | 7 (10.9) | 2 (3.8) |  |
| **Age of ART initiation (years)** |  |  |  |  |  |  |  |  |  |
| 0–4 | 7 (2.6) | 16 (9.5) | **0.009** | 0 (0.0) | 0 (0.0) | NA | 7 (10.8) | 16 (34.0) | 0.008* |
| 5–9 | 34 (12.8) | 16 (9.5) |  | 0 (0.0) | 0 (0.0) |  | 34 (52.3) | 16 (34.0) |  |
| 10–14 | 21 (7.9) | 11 (6.5) |  | 0 (0.0) | 0 (0.0) |  | 21 (32.3) | 11 (23.4) |  |
| ≥15 | 203 (76.6) | 125 (74.4) |  | 200 (100) | 121 (100) |  | 3 (4.6) | 4 (8.5) |  |
| **HPV vaccine, ≥1 dose (self-reported)** |  | 171 (97.7) |  |  | 121 (99.2) |  |  | 50 (94.3) |  |
| **Verified number of doses** |  |  |  |  |  |  |  |  |  |
| 0 doses |  | 1 (0.6) |  |  | 0 (0) |  |  | 1 (1.9) |  |
| 1 dose |  | 23 (13.1) |  |  | 15 (12.3) |  |  | 8 (15.1) |  |
| 2 doses |  | 116 (66.3) |  |  | 81 (66.4) |  |  | 35 (66.0) |  |
| 3 doses |  | 17 (9.7) |  |  | 11 (9.0) |  |  | 6 (11.3) |  |
| Not verified |  | 18 (10.3) |  |  | 15 (12.3) |  |  | 3 (5.7) |  |
| **Probable vaccination** | 6 (2.3) |  |  | 4 (2.0) |  |  | 2 (3.1) |  |  |

Abbreviations: WLHIV, women living with HIV; WLHIV-nPA, women living with HIV whose HIV was non-perinatally acquired; WLHIV-PA, women living with HIV whose HIV was perinatally acquired.
NA: One or more cells were empty (or all in one category); therefore, Chi-square/Fisher’s exact test could not be calculated.
\*Indicates p-value computed using Fisher’s exact test; otherwise, the Chi-square test was used.
<sup>a</sup> In the 2019–2020 study, most participants (n=163; 124 WLHIV-nPA , 39 WLHIV-PA) with viral loads <400 did not have a numeric value for viral load. In the 2023–2024 study, 163 WLHIV (112 WLHIV-nPA, 51 WLHIV-PA) have a viral load <200 copies/mL, and 2 WLHIV (both WLHIV-nPA) had a viral load of 200–400 copies/mL.

